# The Juno respiratory function monitor in teaching newborn facemask ventilation to non-neonatal specialist practitioners: a randomised controlled trial

**DOI:** 10.64898/2026.12.05.26368117

**Authors:** Adam C. Heathcote, A. Wilson, U. Akhtar, Z. Dempsey, M. N. Cooper, J. Davis

## Abstract

**Aim:** Effective neonatal facemask ventilation requires an adequate mask seal, but first responders are often non-neonatal practitioners with limited experience. The Juno respiratory function monitor (RFM; ResusRight, NSW, Australia) displays real-time feedback on mask leak, rate and volume. We aimed to determine whether adding Juno RFM feedback to standard training improves facemask ventilation in non-neonatal health professionals.

**Methods:** Parallel-group randomised controlled trial during Newborn Emergency Transport Service WA outreach courses in metropolitan and regional Western Australia. Participants were randomised to standard training with a T-piece resuscitator and preterm mannequin (control) or standard training plus Juno RFM feedback (intervention). Each completed 30-second ventilation assessments before and after training, with the Juno blinded. The primary outcome was a ≥10% improvement from baseline in the proportion of inflations with <30% leak. Secondary outcomes were inflations with <30%, 30-60% and >60% leak, respiratory rate and tidal volume. Leak categories were compared using mixed-effects logistic regression (group-by-time interaction, participant random intercept).

**Results:** Of 68 participants screened, 67 were randomised (33 control, 34 intervention). The primary outcome was achieved by 11/31 (35.5%) control and 13/33 (39.4%) intervention participants (OR 1.18, 95% CI 0.43-3.30; p=0.70). Across 2,498 inflations, the odds of <30% leak increased more after training with Juno RFM than with standard training (interaction OR 4.42, 95% CI 2.80-6.99; p<0.001).

**Conclusion:** Adding Juno RFM feedback did not increase the proportion of participants improving by ≥10%, but increased the proportion of inflations with low leak after training.

**Trial registration:** Australian New Zealand Clinical Trials Registry, ACTRN12625001100482 (http://www.anzctr.org.au). Registered 9 October 2025.

## Introduction

Neonatal resuscitation is frequently delivered by clinicians without specialist neonatal expertise, despite 5-10% of newborns requiring respiratory support at birth^1, 2^. Birth asphyxia is a significant cause of neonatal morbidity and mortality, particularly in less resourced settings where there is limited access to neonatal health care professionals (NHCPs) with regular experience or adequate equipment ^3, 4^. Newborns who are not spontaneously breathing or who have inadequate respiration at birth, effective ventilation is essential to successful resuscitation ^2^.

Effective ventilation requires adequate facemask seal. Masks are a common issue during facemask ventilation and result from an inadequate seal over the newborn’s nose and mouth ^5, 6^. Poor technique may also cause insufficient or excessive tidal volumes (V_T_), which can lead to lung volutrauma or atelectotrauma. This may be an early inflammatory insult, increasing the risk of bronchopulmonary dysplasia in susceptible infants ^7^. During face-mask ventilation, leak can exceed 50% despite the operator’s experience ^8, 9^. Tidal volume delivery varies between infants and fluctuates within the same infant, as airway resistance, compliance, and lung volume vary over time and disease state ^6^. During positive-pressure ventilation in delivery room stabilisation, the median proportion of inflations per infant was 36% within the target tidal volume range, 42% exceeded it, and 10% were below it ^6^.

Neonatal resuscitation training reduces neonatal mortality, and simulation-based learning is an important modality to practice airway management skills without exposing patients to adverse events ^10, 11^. Conventional newborn resuscitation training performed on mannequins relies on visual feedback from instructors on chest rise and fall ^12^. Respiratory function monitors (RFMs) can be used for training and reduce mask leak and tidal volume through direct feedback ^8 13-15^.

The Juno monitor (ResusRight, NSW, Australia) is a portable in-line respiratory device training aid that provides real-time feedback on leak %, respiratory rate, and tidal volume for each delivered breath. It is designed for education and has a graphic interface for easier user experience ^13^. In a randomised mannequin study, the Juno respiratory function monitor reduced mask leak and improved the delivery of target tidal volumes during simulated neonatal positive pressure ventilation by experienced neonatal staff ^13^.

This study aims to determine whether the Juno monitor is an effective educational tool for improving facemask ventilation compared with a standard teaching approach among non-neonatal healthcare professionals (NNHCPs). We hypothesise that training with the Juno device will improve mask technique by decreasing leak and improving target respiratory rate and tidal volumes compared to standard training alone.

## Methods

### Study design

We conducted a prospective parallel-group superiority randomised controlled trial with a 1:1 allocation, without crossover in accordance with the CONSORT 2025 statement^16^. Participants were recruited during the registration process for the Neonatal Stabilisation and Transport Readiness (NeoSTARs) courses, which were delivered in 2025 at Perth Children’s Hospital (PCH) and at two regional sites in Port Hedland and Geraldton, Western Australia. NeoSTARs is a one-day course and the core of the Newborn Emergency Transport Service WA regional outreach education programme. It is aimed at NNHCPs working in regional settings and focuses on the initial stages of newborn resuscitation and stabilisation. The course administrative organiser preselected the regional sites. There was no patient or public involvement in the design, conduct or reporting of this mannequin-based study. There were no changes to the trial design, eligibility criteria, interventions or outcomes after the trial commenced.

### Ethical and governance approval

Ethics and goveranve approval was obtained from the Child and Adolescent Health Service Human Research Ethics Committee (RGS0000007297) in March 2025. The trial was registered with the Australian New Zealand Clinical Trials Registry (ACTRN12625001100482)

### Eligibility criteria

All individuals registered to attend the NeoSTARs courses were invited to participate in the study at the beginning of the day and a member of the research team (AW, AH, or UA) obtained written informed consent before any interventions were undertaken. Participants were eligible for inclusion if they were enrolled in the course, were not a recognised neonatal specialist doctor or nurse (normal scope practice in a general adult or paediatric setting with limited neonatal exposure and no training in the last 5 years) and provided written informed consent. Individuals were excluded if they were recognised neonatal specialist physicians, nurses, or if they declined to provide informed consent.

### Randomisation

Participants were randomly allocated in a 1:1 ratio to the intervention or control group using a computer-generated block randomisation schedule with block sizes (four or six). Randomisation was stratified by two predefined strata according to role (1) medical and (2) nursing/midwifery to ensure balanced allocation between groups within each stratum. An independent investigator not involved in participant recruitment or outcome assessment generated the randomisation sequence prior to study commencement using *sealedenvelope*.*com* (London, UK, https://www.sealedenvelope.com). This investigator concealed the sequence until the day of the course when groups were allocated.

### Blinding

Participants and instructors were aware of group assignment. Standard and Juno groups were trained separately for simulation and skills sessions. Participants were not blinded to group allocation because of the clear differences between the training hardware. During the pre- and post-training ventilation assessments, both participants and instructors were blinded to the digital feedback displayed by the Juno monitor, which operated in a blinded (research) mode. The statistician remained blinded to group allocation throughout the data analysis.

### Control comparison group

During the airway station, participants in the control group received standard facemask training, consisting of preterm mannequin (Lifecast Body Simulation Ltd, London, UK) with a T-piece resuscitator and mask (Fisher and Playkel, Auckland, NZ.), with supportive corrective techniques. Participants practised their facemask technique under the guidance of the workshop facilitator (an experienced neonatologist) until acceptable chest rise and fall were achieved. Training was delivered in a group format to between 8-10 participants at a time. Each participant then had the opportunity to practice one-on-one during the airway station of the NeoSTARs course, which is 45 minutes in duration.

#### Interventions

The intervention group received the same standard training with the addition of Juno monitor feedback. The Juno monitor was placed in-line with the facemask to collect data (Figure 1). We used a premature infant mannequin (Lifecast Body Simulation Ltd, London, UK) resembling a 28-week gestation newborn (Figure 1). Breaths were delivered with a size small (42mm diameter) facemask and T-piece (Neopuff) resuscitator (Fisher & Paykel Healthcare, Auckland, New Zealand) using preterm resuscitation settings of: 8 L/min gas flow, peak inspiratory pressure (PIP) 25 cm H_2_0 and peak end expiratory pressure (PEEP) 5 cm H_2_0. The display showed mask leak, tidal volume, and respiratory rate, enabling participants to adjust technique in response to the monitor’s feedback with assistance from the facilitator.

**Figure 1.**
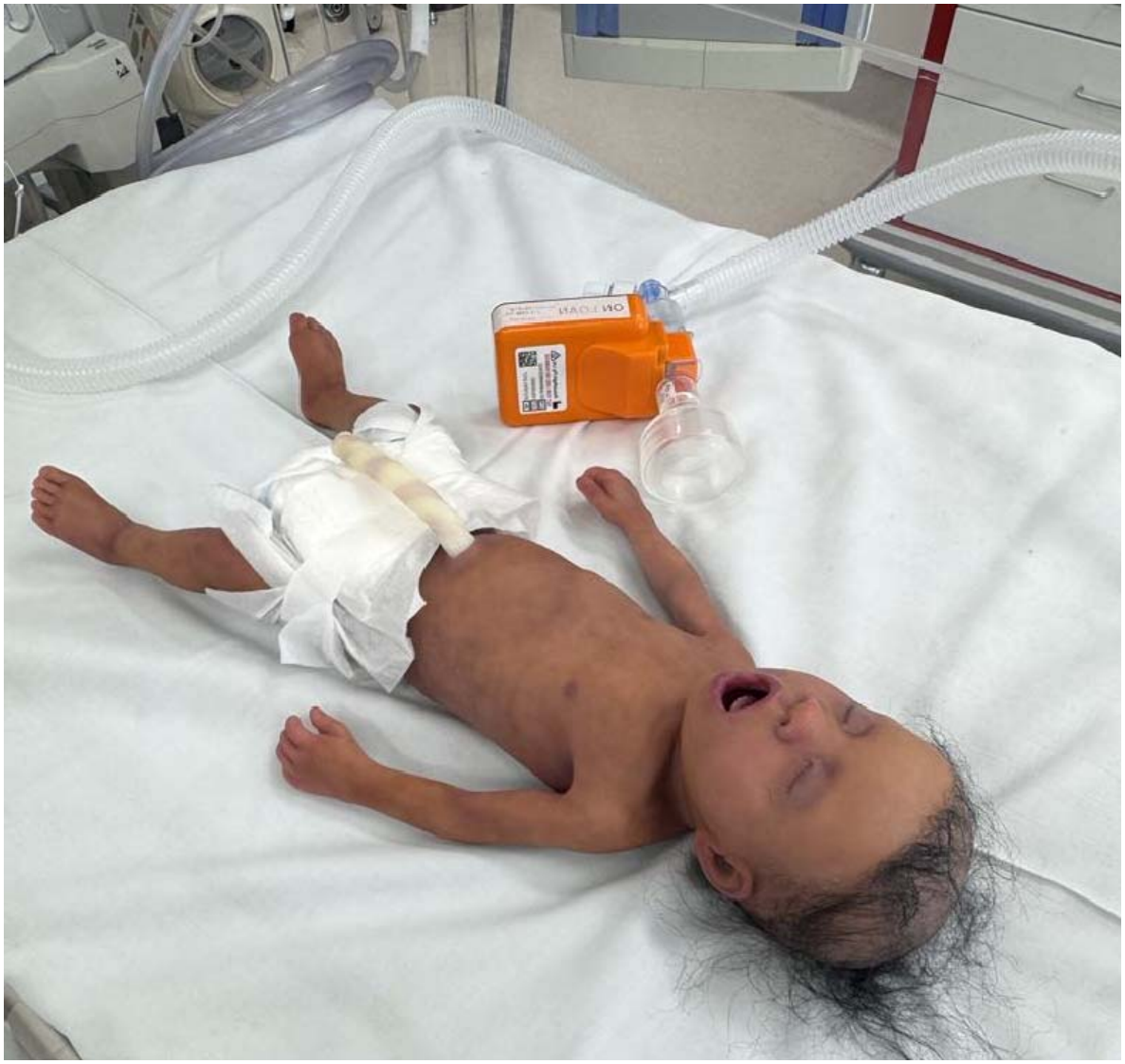
Neonatal manikin positioned supine on a resuscitation/procedure table, demonstrating the experimental respiratory support setup used in the trial. The manikin is connected via corrugated ventilator tubing to an orange-bodied respiratory device (consistent with the Juno RFM unit referenced in your other work), fitted with a face mask and a clear reservoir attachment, positioned beside the manikin’s head. The device is suspended from an overhead gantry/rail system. A nappy is fitted, and the umbilical area is dressed. The setup illustrates the mask/device interface and tubing configuration as used during simulated training or protocol testing for the study.

### Assessment and outcomes

All participants completed a baseline assessment in which they were instructed to deliver 30 seconds of facemask ventilation with the Juno monitor in blinded mode (i.e. digital feedback blinded to both participant and instructor). After completing their respective training, both groups performed an airway simulation comprising 30 seconds of ventilating the preterm mannequin with the Juno digital feedback blinded to both participant and instructor.

The primary outcome was the proportion of participants achieving a predefined *improvement* in mask-seal performance of ≥10% from their baseline, measured as the proportion of inflations with mask leak <30% As this was a mannequin-based study, no patient harms could occur and none were assessed. No adverse events were reported by participants. Secondary outcomes included the proportion of inflations with <30%, 30-60%, and >60% mask leak; the number of inflations in the target respiratory range (30-60 breaths per minute [bpm); and tidal volumes delivered (ml).

### Juno acceptability and feedback

We assessed Juno acceptability using post-course evaluations completed by course participants. Participants rated their Juno RFM experience on a five-point star scale (1–5) and with free text comments. Higher numerical ratings indicate a more positive experience

### Sample size

We determined sample size by simulation using parameters from a previous study of the Juno respiratory function monitor (RFM) with a T-piece resuscitator on a preterm manikin^13^. The simulation assumed that the proportion of inflations with <30% mask leak would be 65% (SD 15%) at baseline in both groups, increasing after training to 85% (SD 15%) in the Juno group and 71.5% (SD 15%) in the standard-training group. Using these assumptions, 1,000 simulated datasets were generated for sample-size estimation before study commencement. Within each simulated dataset, improvement was defined as a ≥10% relative increase from baseline in the proportion of inflations with <30% leak, and the proportion achieving this threshold was compared between groups using Pearson’s chi-squared test. The prespecified calculation indicated that 60 participants (30 per group) would provide >80% power at a two-sided α of 0.05, allowing for 10% attrition.

### Statistical analysis

Pre- and post-training files were matched to each candidate’s unique identification number. Mask leak percentage was calculated using the formula ((Vti−Vte)/Vte) ×100, and each inflation was categorised as <30%, 30-60% or >60% face mask leak. We compared groups using data in the form of one row per person and a univariate logistic regression model to estimate odds ratios (OR) and 95% confidence intervals (95% CI) for the between-group difference; we used similar linear regression models for continuous outcomes. In addition, a more comprehensive generalised logistic mixed-effects model was used, with data in the form of one row per inflation per person (random intercept term and group by assessment interaction), to estimate the OR and 95% CI for the difference between groups, adjusted for pre-training performance; similar linear mixed-effects models were used for continuous outcomes. No interim analyses were planned or performed.

For the Juno acceptability and feedback, we considered ratings of 4 or 5 positive. We pooled ratings across the cohort and summarised them descriptively using means and response distributions. Free-text comments relating to Juno were reviewed to identify recurring themes regarding usability, perceived value and practical limitations.

All analyses were completed in R (*R: A language and* environment for statistical computing, R core team, R Foundation for Statistical Computing, Vienna, Austria. https://www.R-project.org). Proportions for the primary outcome are described for the whole group. For secondary outcomes, leak proportions, tidal volumes and respiratory rate are described as median and interquartile range.

### Results

Across four NeoSTARs courses in April, May, October and November 2025, we screened 68 participants for inclusion: two courses at PCH and two in regional Western Australia (Port Hedland and Geraldton). We excluded one participant due to prior neonatal experience, resulting in a cohort of 67 recruited participants. Recruitment stopped when the sample size had been completed (surpassed). Figure 2 represents the participant flow diagram for analysis. Participants’ professional backgrounds were similar across groups and are described in Table 1. Training was delivered as planned in both groups, with no deviations from the protocol, and both groups received the same course content except for the airway station. All randomised participants were analysed as allocated.

**Table 1.** Professional background of the participants and location of Neonatal Stabilisation and Transport Readiness (NeoSTARs) courses as split into standard training and Juno RFM groups.

| Characteristic | Standard Training*<br>(n=33) | Juno Training*<br>(n=34) |
|---|---|---|
| Role |  |  |
| Nurse/Midwife | 21 (63.6%) | 20 (58.8%) |
| Senior Doctor | 7 (21.2%) | 7 (20.6%) |
| Training Doctor | 5 (15.2%) | 7 (20.6%) |
| Location |  |  |
| Geraldton | 10 (30.3%) | 9 (26.5%) |
| PCH | 17 (51.5%) | 17 (50.0%) |
| Port Hedland | 6 (18.2%) | 8 (23.5%) |

**Table 2.** Primary and secondary leak outcomes. The primary outcome was participant-level improvement, defined as a ≥10% increase in inflations with <30% leak. Secondary outcomes included leak expressed as a proportion of individual inflations, categorised as <30%, 30–60%, and >60% leak. Values are reported as counts and percentages. For each leak category, odds ratios (ORs) with 95% confidence intervals (CIs) represent the group × time interaction from a mixed-effects logistic regression model with participant included as a random intercept. The interaction estimates the relative pre-to-post change in Juno compared with standard training. *There are missing data in three cases in the standard group and one in the Juno group.

| Outcome |  | Standard | Juno | Effect<br>(Juno vs Standard) | p |
|---|---|---|---|---|---|
| Improvement ≥10% (<30% leak)* |  | 11/31 (35.5%) | 13/33(39.4%) | 1.18 (0.43–3.30) | 0.7 |
| Inflation leak |  |  |  |  |  |
| <30% | Before | 315 / 526 (59.9%) | 397/ 614 (64.7%) |  |  |
|  | After | 303 / 610 (49.7%) | 557/ 740 (75.3%) | 4.42 (2.80–6.99) | **<0.001** |
| 30–60% | Before | 87 / 526 (16.5%) | 34 / 614 (5.5%) |  |  |
|  | After | 100 / 610 (16.4%) | 44 / 740 (5.9%) | 1.22 (0.64–2.31) | 0.55 |
| >60% | Before | 124 / 526 (23.6%) | 183 / 614 (29.8%) |  |  |
|  | After | 207 / 610 (33.9%) | 139 / 740 (18.8%) | 0.18 (0.11–0.29) | **<0.001** |

**Figure 2.**
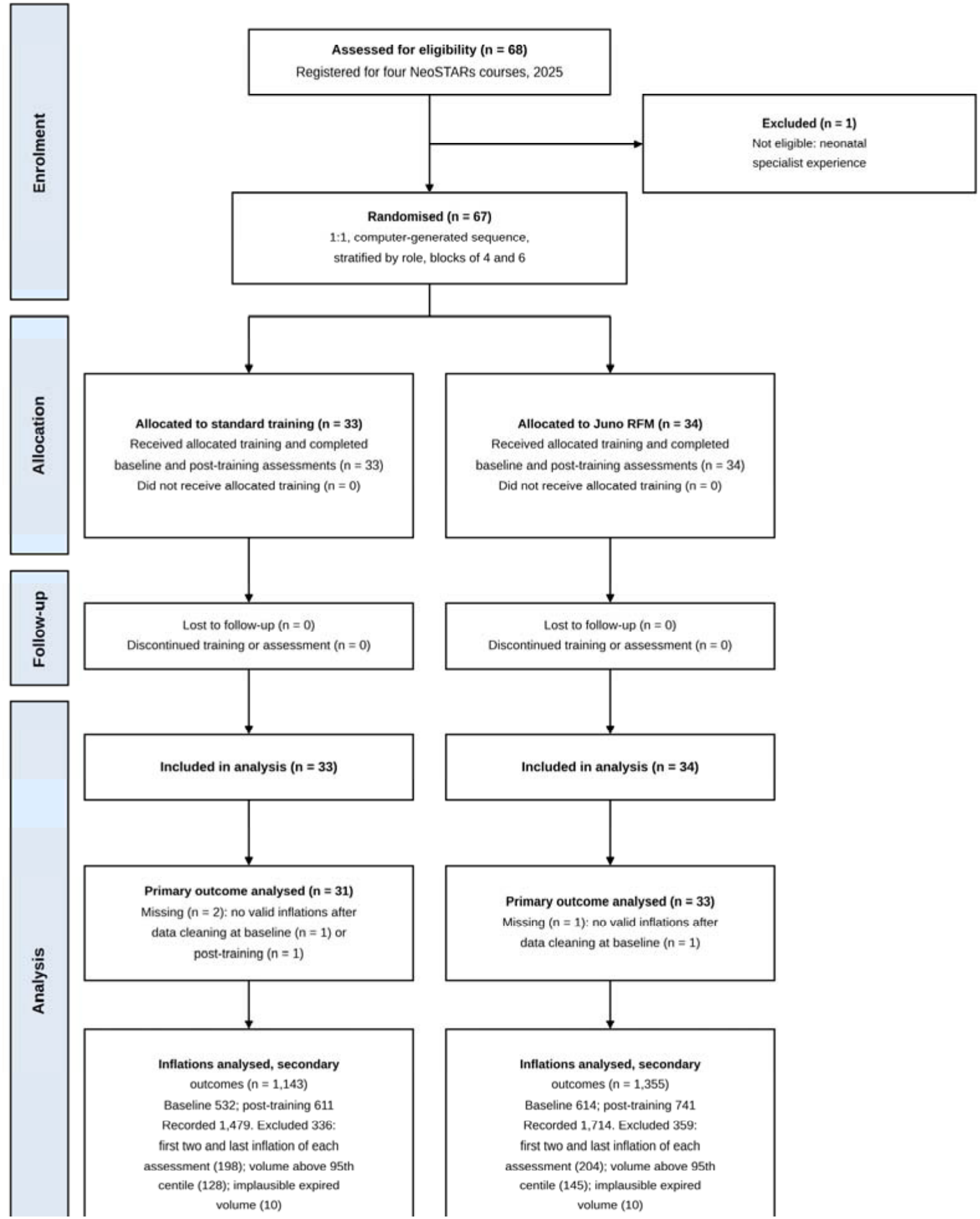
Participant recruitment, randomisation and inclusion in the analysis. Sixty-eight healthcare professionals attended four NeoSTARS courses. One participant in the Juno group was excluded because of prior neonatal specialist experience, leaving 67 participants in the final analysis (standard training, n=33; Juno training, n=34).

**Figure 3.**
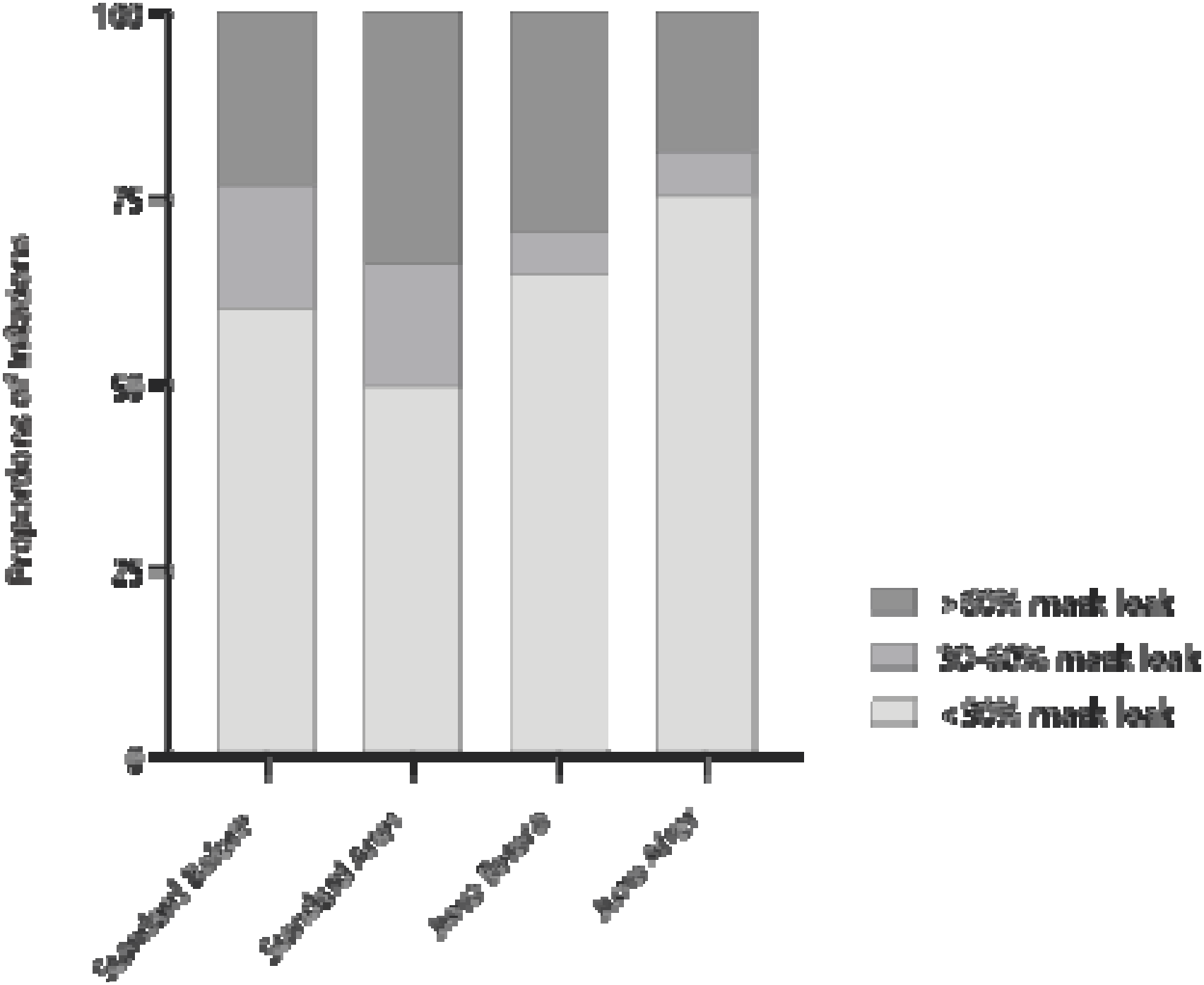
Distribution of mask leak before and after training. Proportions of inflations with <30%, 30–60%, and >60% mask leak are shown before and after standard or Juno training. Following Juno training, the proportion of inflations with <30% leak increased and the proportion with >60% leak decreased, whereas the opposite pattern was observed following standard training. Between-group differences in change were assessed using mixed-effects logistic regression with participant included as a random intercept.

### Primary Outcome

The proportion of participants achieving an *improvement* in mask-seal performance of ≥10% from their baseline assessment, measured as the proportion of their inflations with leak <30%, was 11/31 (35.5%) in the standard training group and 13/33 (39.4%) in the Juno group (OR 1.18, 95% CI 0.43–3.30; p = 0.70). Three participants had no usable inflations at one time point (all inflations exceeded the volume cut-off) and were excluded from the primary analysis.

### Secondary outcomes

Of 2,498 total inflations, 2,490 were analysed. We excluded eight inflations with leak values between −15% and 0%, reflecting minor measurement variability between inspired and expired tidal volumes rather than true negatives.

### Mask leak

In the Juno RFM group, inflations with <30% leak increased from 64.7% to 75.3% but decreased from 59.9% to 49.7% following standard training (OR 4.42, 95% CI 2.80–6.99; p<0.001). Inflations with >60% leak decreased from 29.8% to 18.8% with Juno RFM training but increased from 23.6% to 33.9% with standard training (OR 0.18, 95% CI 0.11–0.29; p<0.001). Inflations with 30–60% leak were less frequent in the Juno RFM group (OR 1.22, 95% CI 0.64–2.31; p=0.55).

### Tidal volumes

In the Juno RFM group, median tidal volume was lower after training (17.3 (15.5 to 20.2) vs 16.8 (12.96 to 19.83) ml; p<0.001) and was similar in the standard group (18.9 (15.8 to 22.5) vs. 18.7 (16.1 to 22.3) ml; p=0.91). Tidal volume decreased more following training in the Juno RFM group than in the standard group (group-by-time mean difference −1.96 mL/kg, 95% CI −2.73 to −1.20; p<0.001).

### Respiratory rate

In the Juno RFM group, the proportion of inflation intervals within the target respiratory rate range (30–60 breaths/min) decreased from 87.4% (508/581) before training to 62.1% (439/707) after training. In the standard training group, the proportion within the target range decreased from 86.0% (430/500) to 83.4% (483/579) after training. Median respiratory rate increased in both groups, 45.9 (40.4–51.7) to 54.9 (47.3–64.7) bpm in Juno RFM and 41.6 (36.5–48.3) to 46.2 (39.4– 52.4) bpm in standard training group. Group-by-time analysis demonstrated an interaction for achieving the target respiratory rate range (OR 0.27, 95% CI 0.11–0.66; p = 0.004).

Changes in tidal volume and respiratory rate in the supplementary material. Following Juno training, delivered tidal volumes were reduced and a greater proportion of inflations were delivered within the target respiratory rate of 30–60 breaths/min (Supplementary Figures S1 and S2).

### Acceptability and Feedback

Participant experience with the Juno RFM was consistently positive. Across the courses, 58/67 (85.3%) participants rated their experience, with a mean rating of 4.7/5. Fifty-six (56/58, 96.6%) rated it 4 or 5/5; no participant rated Juno below 3/5. Free-text feedback described the value of real-time and volume feedback and the potential usefulness of Juno as an adjunct to neonatal resuscitation training.

## Discussion

In this randomised controlled trial, adding the Juno RFM monitor to standard training reduced mask leak in breaths delivered to a preterm mannequin. It increased ‘no-leak’ and decreased ‘high-leak’ ventilations delivered. NNHCPs assigned to the Juno-assisted group had greater ability to deliver ventilation breaths at the required respiratory rate and at a reduced volume compared to standard training alone.

Participants in the Juno RFM group better optimised mask seal following training. The reduction in <30% leak in the standard training group is consistent with reports that mask leak and tidal volume are highly variable in both simulation and clinical neonatal resuscitation practice ^6, 17, 18^. RFMs, in other reports, have reduced mask leak, reflecting that practitioners were able to respond to real-time feedback ^14, 19, 20^. The Juno RFM has previously been shown to reduce the proportion of inflations with mask leak > 60% across mannequin sizes and ventilation devices e.g. T-piece or bag valve ^13^. Previous RFM studies have compared training with RFM feedback visible versus masked; in contrast, we directly compared Juno RFM-assisted training with conventional training without an RFM^19^. We speculate that the increase in <30% leak in the Juno intervention group was due to adjustments in facemask technique. The positive participant evaluations provide complementary evidence of Juno’s acceptability as a neonatal resuscitation training tool.

Excessive tidal volume during neonatal resuscitation is common and difficult to recognise clinically. Visual assessment of chest expansion is a poor surrogate for delivered tidal volume, and observational studies demonstrate considerable variation in tidal volumes during neonatal resuscitation ^21, 22^. In preterm infants receiving positive-pressure ventilation at birth, tidal volumes >6 ml/kg have been associated with higher rates of IVH (51% vs 13%) and severe IVH (27% vs 6%) ^23^. Experimental studies have shown that brief exposure to excessive tidal volumes can initiate lung injury and disrupt cerebral haemodynamics, producing cerebral inflammation, oxidative stress and vascular injury ^24, 25^. The reduction in breath volume following Juno-assisted training suggests that real-time objective feedback may address an important limitation of conventional neonatal ventilation training by allowing clinicians to recognise and correct otherwise difficult-to-detect excessive ventilation. In our study, inflation pressures and delivered volumes could not be altered during assessment, so the clinical significance of the observed reduction remains uncertain.

Unexpectedly, training with the Juno RFM was associated with faster inflation during simulation. The rate rose in both groups, but about twice as much with Juno RFM. This group also had less target rate attainment than the conventional group (88% vs 64%), mostly because inflations were above 60/min. This is consistent with single-arm studies reporting higher rates after RFM-guided training ^20, 26^. It is possible is attentional: the Juno display foregrounds mask leak and tidal volume ^13^, which is where users look most ^27^, and this may displace internal pacing. Clinical importance is uncertain. These rates exceed Australian ^28^, and North American (40–60/min) and European (30/min) recommendations^29^, and higher rates were associated with poorer lung aeration in term and near-term newborns^29^. Guideline rates are not gestation-specific, and faster rates may be appropriate for very preterm infants, whose spontaneous expiratory times at birth are shorter^30^. RFM training should nevertheless include explicit rate coaching, such as a metronome^31^

The important feature of our study is its focus on non-neonatal healthcare professionals working in non-tertiary settings, where exposure to neonatal resuscitation may be infrequent. Maintaining neonatal resuscitation readiness in these environments is challenging; previous studies in rural hospitals have demonstrated limited recent exposure to advanced resuscitation skills and lower levels of knowledge and confidence among some providers ^32^. This is particularly relevant because neonatal resuscitation skills deteriorate over time, and repeated practice is associated with improved skill retention ^33, 34^. Importantly, recent work developing RFM-based ventilation training has involved clinicians working in tertiary neonatal care, whereas our study evaluates this technology in clinicians for whom neonatal resuscitation is not routine clinical practice ^20^. This represents an important target population for training interventions that provide immediate, objective feedback and facilitate effective deliberate practice.

Strengths also include the use of realistic T-piece resuscitator settings consistent with International Liaison Committee on Resuscitation (ILCOR) best practice in preterm resuscitation, and a mannequin representing a 28-week gestation newborn, which added realism to the simulation. Outreach education in regional locations allowed participants to gain resuscitation experience in their normal working environment, making the findings more generalisable to everyday practice.

We conducted the study over one year across four sites during NeoSTARs courses. Several limitations should be considered. Although all participants were non-specialists, course attendance was voluntary, and participants likely had a particular interest in neonatal resuscitation and motivation to develop their skills. Consequently, their baseline knowledge and performance may not represent the broader population of NNHCPs, introducing potential selection bias. Improvements observed in simulation may not persist long term or translate directly to clinical care. Several factors during ventilation, such as optimal RFM placement, provider experience, and device type, can significantly affect ventilation quality. Mannequin lungs do not fully reflect human infant physiology, and volume was difficult to interpret because it is influenced by multiple factors, including lung compliance, resistance, and anatomy ^20, 35^.

## Conclusion

Juno RFM-assisted training improved facemask ventilation performance compared with conventional training in non-neonatal healthcare professionals, reducing both mask leak and delivered tidal volume. By providing immediate, objective feedback on ventilation performance, the Juno RFM offers a practical adjunct to conventional neonatal resuscitation training, particularly for clinicians who have limited opportunities to practise these skills in routine clinical care.

## Data Availability

All data produced in the present study are available upon reasonable request to the authors

## Reporting guideline

This randomised controlled trial is reported in accordance with the CONSORT 2025 statement.

The completed checklist is provided as supplementary material.

## Author contributions

JD and AW devised the concept for the study. AH, AW, MC and JD wrote the protocol. AW, UA and AH conducted the trial. UA, JD and AH wrote the manuscript. ZD and MC provided statistical support.

## Data availability

De-identified participant data and the statistical analysis code are available from the corresponding author upon reasonable request, following publication and subject to a data sharing agreement. The protocol and data analysis plan are available upon request.

## References

[1] Melendi M, Zanno AE, Holmes JA, Chipman M, Cutler A, Stoddard H, et al. Development and Evaluation of a Rural Longitudinal Neonatal Resuscitation Program Telesimulation Program (MOOSE: Maine Ongoing Outreach Simulation Education). Am J Perinatol. 2025;42:796–805.

[2] Kapadia P, Hurst C, Harley D, Flenady V, Johnston T, Bretz P, et al. Trends in neonatal resuscitation patterns in Queensland, Australia — A 10-year retrospective cohort study. Resuscitation. 2020;157:126–32.

[3] Patel AB, Bang A, Kurhe K, Bhargav S, Hibberd PL. What Helping Babies Breathe knowledge and skills are formidable for healthcare workers? Frontiers in Pediatrics. 2023;10.

[4] Wall SN, Lee AC, Niermeyer S, English M, Keenan WJ, Carlo W, et al. Neonatal resuscitation in low-resource settings: What, who, and how to overcome challenges to scale up? International Journal of Gynecology & Obstetrics. 2009;107:S47–S64.

[5] Barton SK, Tolcos M, Miller SL, Roehr CC, Schmölzer GM, Davis PG, et al. Unraveling the Links Between the Initiation of Ventilation and Brain Injury in Preterm Infants. Frontiers in Pediatrics. 2015;3.

[6] Thomann J, Rueegger CM, Gaertner VD, O’Currain E, Kamlin OF, Davis PG, et al. Tidal volumes during delivery room stabilization of (near) term infants. BMC pediatrics. 2022;22:543–6.

[7] Diggikar S, Ramaswamy VV, Koo J, Prasath A, Schmölzer GM. Positive Pressure Ventilation in Preterm Infants in the Delivery Room: A Review of Current Practices, Challenges, and Emerging Technologies. Neonatology (Basel, Switzerland). 2024;121:288–97.

[8] Wood FE, Morley CJ, Dawson JA, Davis PG. A respiratory function monitor improves mask ventilation. Archives of Disease in Childhood - Fetal and Neonatal Edition. 2008;93:F380–F1.

[9] Wood FE, Morley CJ. Face mask ventilation – the dos and don’ts. Seminars in Fetal and Neonatal Medicine. 2013;18:344–51.

[10] Patel A, Khatib MN, Kurhe K, Bhargava S, Bang A. Impact of neonatal resuscitation trainings on neonatal and perinatal mortality: a systematic review and meta-analysis. BMJ paediatrics open. 2017;1:e000183–e.

[11] Yousef N, Soghier L. Neonatal airway management training using simulation-based educational methods and technology. Seminars in Perinatology. 2023;47:151822.

[12] Australian New Zealand Committee on Resuscitation. ANZCOR Guideline 13.4 – Airway Management and Mask Ventilation of the Newborn. 2021.

[13] Tracy MB, Hinder M, Morakeas S, Lowe K, Priyadarshi A, Crott M, et al. Randomised study of a new inline respiratory function monitor (Juno) to improve mask seal and delivered ventilation with neonatal manikins. Archives of Disease in Childhood - Fetal and Neonatal Edition. 2024;109:535–41.

[14] Dalley AM, Hodgson KA, Dawson JA, Tracy MB, Davis PG, Thio M. Introducing a novel respiratory function monitor for neonatal resuscitation training. Resuscitation Plus. 2024;17:100535.

[15] Loganathan PK, Ashton C, Harrold E, Wigston S, Doan LMT, Occhipinti A. Use of real-time respiratory function monitor improves neonatal face mask ventilation: Cross-over simulation study. Pediatric anesthesia. 2025;35:66–74.

[16] Hopewell S, Chan AW, Collins GS, Hróbjartsson A, Moher D, Schulz KF, et al.CONSORT 2025 statement: updated guideline for reporting randomised trials. Bmj. 2025;389:e081123.

[17] Van Zanten HA, Kuypers KLAM, Van Zwet EW, Van Vonderen JJ, Kamlin COF, Springer L, et al. A multi-centre randomised controlled trial of respiratory function monitoring during stabilisation of very preterm infants at birth. Resuscitation. 2021;167:317–25.

[18] De Medeiros SM, Mangat A, Polglase GR, Sarrato GZ, Davis PG, Schmölzer GM. Respiratory function monitoring to improve the outcomes following neonatal resuscitation: a systematic review and meta-analysis. Archives of Disease in Childhood - Fetal and Neonatal Edition. 2022;107:589–96.

[19] O’Currain E, Thio M, Dawson JA, Donath SM, Davis PG. Respiratory monitors to teach newborn facemask ventilation: a randomised trial. Archives of Disease in Childhood - Fetal and Neonatal Edition. 2019;104:F582–F6.

[20] Ni Chathasaigh CM, Smiles L, Curley AE, O’Currain E. Newborn face mask ventilation training using a standardised intervention and respiratory function monitor: a before and after manikin study. Archives of disease in childhood Fetal and neonatal edition. 2024;109:505–10.

[21] Poulton DA, Schmölzer GM, Morley CJ, Davis PG. Assessment of chest rise during mask ventilation of preterm infants in the delivery room. Resuscitation. 2011;82:175–9.

[22] Vaidya R, Visintainer P, Singh R. Tidal volume measurements in the delivery room in preterm infants requiring positive pressure ventilation via endotracheal tube-feasibility study. J Perinatol. 2021;41:1930–5.

[23] Mian Q, Cheung PY, O’Reilly M, Barton SK, Polglase GR, Schmölzer GM. Impact of delivered tidal volume on the occurrence of intraventricular haemorrhage in preterm infants during positive pressure ventilation in the delivery room. Arch Dis Child Fetal Neonatal Ed. 2019;104:F57–f62.

[24] Hillman NH, Moss TJ, Kallapur SG, Bachurski C, Pillow JJ, Polglase GR, et al. Brief, large tidal volume ventilation initiates lung injury and a systemic response in fetal sheep. Am J Respir Crit Care Med. 2007;176:575–81.

[25] Polglase GR, Miller SL, Barton SK, Baburamani AA, Wong FY, Aridas JD, et al. Initiation of resuscitation with high tidal volumes causes cerebral hemodynamic disturbance, brain inflammation and injury in preterm lambs. PLoS One. 2012;7:e39535.

[26] Rød I, Jørstad A-K, Aagaard H, Rønnestad A, Solevåg AL. Advanced Clinical Neonatal Nursing Students’ Transfer of Performance: From Skills Training With Real-Time Feedback on Ventilation to a Simulated Neonatal Resuscitation Scenario. Frontiers in Pediatrics. 2022;10.

[27] Katz TA, Weinberg DD, Fishman CE, Nadkarni V, Tremoulet P, Te Pas AB, et al. Visual attention on a respiratory function monitor during simulated neonatal resuscitation: an eye-tracking study. Arch Dis Child Fetal Neonatal Ed. 2019;104:F259–f64.

[28] ANZCOR. Guideline 13.4 – Airway Management and Mask Ventilation of the Newborn. 2021.

[29] Holte K, Ersdal HL, Eilevstjønn J, Thallinger M, Linde J, Klingenberg C, et al. Predictors for expired CO(2) in neonatal bag-mask ventilation at birth: observational study. BMJ Paediatr Open. 2019;3:e000544.

[30] te Pas AB, Davis PG, Kamlin CO, Dawson J, O’Donnell CP, Morley CJ. Spontaneous breathing patterns of very preterm infants treated with continuous positive airway pressure at birth. Pediatr Res. 2008;64:281–5.

[31] Cocucci C, Madorno M, Aguilar A, Acha L, Szyld E, Musante G. A metronome for pacing manual ventilation in a neonatal resuscitation simulation. Arch Dis Child Fetal Neonatal Ed. 2015;100:F47–9.

[32] Jukkala AM, Henly SJ. Provider readiness for neonatal resuscitation in rural hospitals. J Obstet Gynecol Neonatal Nurs. 2009;38:443–52.

[33] Skidmore MB, Urquhart H. Retention of skills in neonatal resuscitation. Paediatr Child Health. 2001;6:31–5.

[34] Tabangin ME, Josyula S, Taylor KK, Vasquez JC, Kamath-Rayne BD. Resuscitation skills after Helping Babies Breathe training: a comparison of varying practice frequency and impact on retention of skills in different types of providers. Int Health. 2018;10:163–71.

[35] Boldingh AM, Solevåg AL, Benth J, Klingenberg C, Nakstad B. Newborn manikin study shows that physicians often fail to detect correct lung compliance when using a self-inflating bag. Acta Paediatr. 2016;105:172–7.

