## Supplemental tables and figures for "The Juno respiratory function monitor in teaching newborn facemask ventilation to non-neonatal specialist practitioners: a randomised controlled trial"

Supplement 1

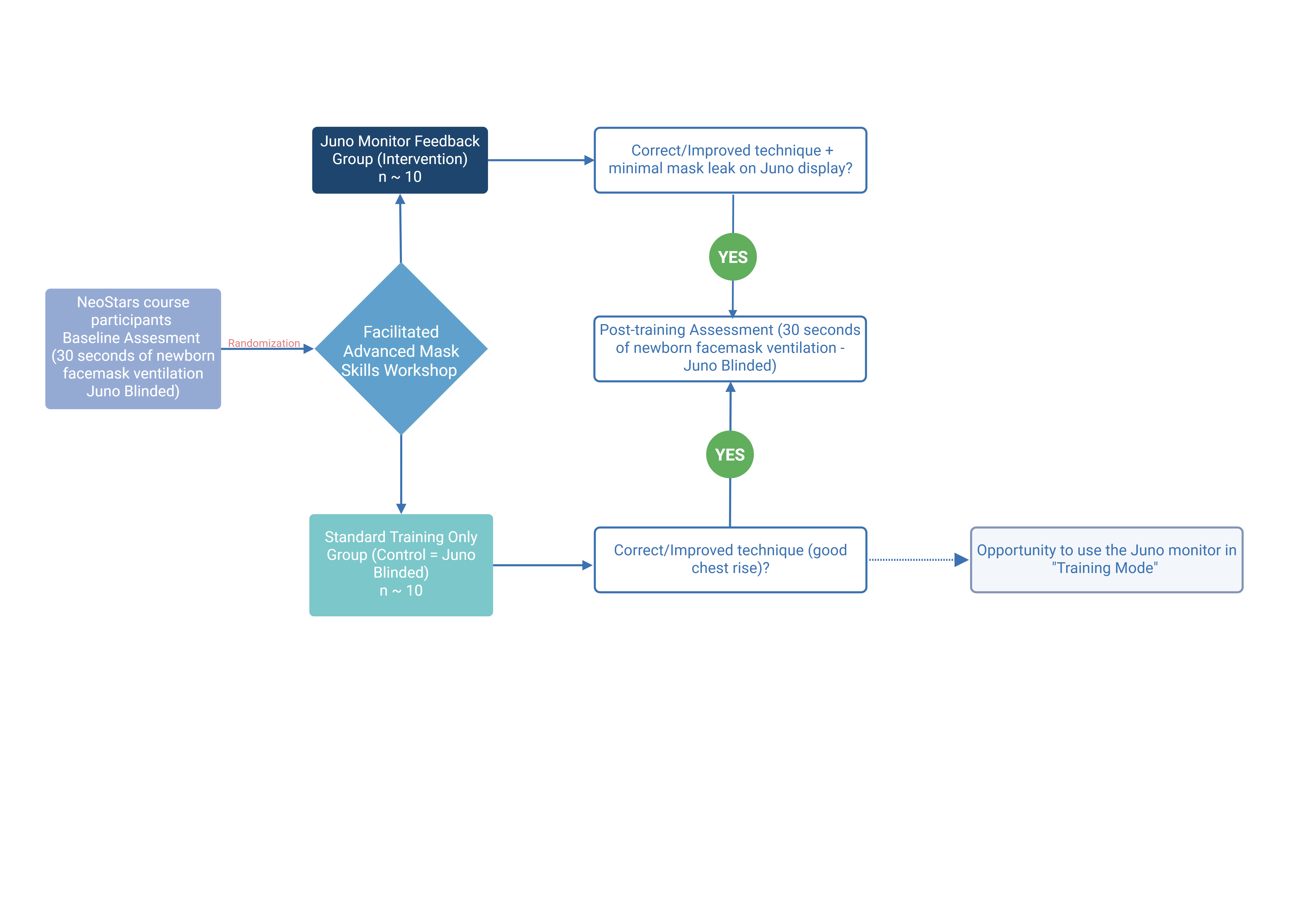

**Supplementary Figure 1.** Simulated Assessment During Advanced Airway Skills Station Flow Diagram

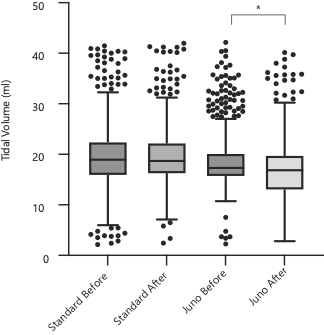

**Supplementary Figure 2. Distribution of tidal volumes before and after training.** Tidal volumes are shown for the standard and Juno groups at before and after training. The standard group demonstrates no change. The Juno group shows a reduction in tidal volumes following training.

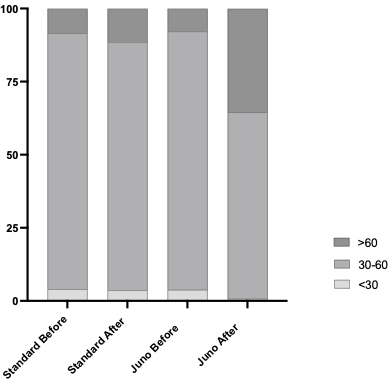

**Supplementary Figure 3. Distribution of respiratory rate before and after training.** The proportion of inflations within respiratory rate categories (<30, 30–60, and >60 breaths per minute) is shown for the standard and Juno groups at baseline and after training. The Juno group demonstrates an increase in inflations within the target range (30–60 breaths per minute) and a reduction in high respiratory rates (>60 breaths per minute), whereas the standard group shows a decrease in target range inflations and an increase in higher respiratory rates following training.
